# HIV transmission via sexual partnerships in compartmental models: a critical review of force of infection equations, and introduction of the effective partnerships adjustment

**DOI:** 10.64898/2026.12.23.26370799

**Authors:** Jesse Knight, Sharmistha Mishra

## Abstract

In compartmental models of HIV transmission, populations are stratified into homogeneous, memoryless states such that timing of transmission within specific sexual partnerships cannot be tracked. These models define the force of infection (incidence rate) via mean rates of partnership change, multiplied by cumulative probabilities of transmission per partnership or partnership-year. In this paper, we critically review the assumptions and limitations of this classic approach, including different variations thereof. We then propose a new approach, the Effective Partnerships Adjustment (EPA), which overcomes several of these limitations, still within the compartmental framework. EPA adds a new population stratification to track individuals in partnerships where transmission has already occurred, and then reduces these individuals’ effective partnerships by one, until they change partners. Unlike changing to a pair-based modelling framework, EPA only adds one stratification per partnership type, and can therefore handle high levels of partnership concurrency. We implemented EPA and three classic variations in an existing model of heterosexual HIV transmission in Eswatini, and examined differences in model outputs under equal and approach-specific (recalibrated) parameters. We found that model outputs were similar between EPA and one classic approach that allowed partnership change rates < 1, whereas two classic approaches that forced partnership change rates to be ≥ 1 severely overestimated transmission via longer partnerships, even after recalibrating parameters, relative to EPA. Thus, some existing model-based evidence may overestimate the contribution of longer partnerships to overall HIV transmission. Adoption of EPA or modest changes to force of infection inputs could correct this bias.

**Significance:** Classic compartmental HIV transmission models define the rate of infections using the average rate of sexual partner change times the total probability of transmission per partnership. Current alternatives to this approach can be prohibitively complicated. We propose a new approach where the rate of infections is defined using the average number of current sexual partners times the rate of transmission per partnership, after removing partnerships where transmission has already occurred. Experiments show that both approaches can produce similar model outputs if partner change rates are input correctly. However, a common practice of approximating partner change rates with numbers of partners reported in the past year can cause the classic approach to overestimate transmission within long-term partnerships.

## 1 Introduction

Compartmental models remain the dominant framework for modelling the transmission dynamics of infectious diseases. In such models, the “force of infection” equation defines the rate at which susceptible individuals acquire infection. In the simplest models, the force of infection *λ* can be defined as:

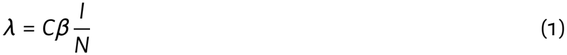

where: *C* is the average contact rate per-person, *β* is the average probability of transmission per contact, and *I*/*N* is the current prevalence of infection.^1^ If the population is stratified into multiple groups *i*, infection is stratified into multiple states *h*, and contacts are stratified into multiple types *p*, then Eq. (1) can be generalized to:

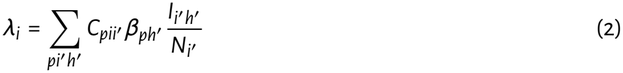

where: *C*_*pii′*_ is the average rate of type-*p* contacts per-person among group *i* with group *i*^′^, *β*_*ph′*_ is the average probability of transmission per type-*p* contact given infection stage *h*^′^, and *I*_*i′h′*_/*N*_*i′*_ is the prevalence of infection state *h*^′^ among group *i*^′^.^2^ The contact matrix *C*_*pii′*_ is often specified to reflect mixing patterns among risk groups, which are key determinants of transmission dynamics [2,3].

The force of infection equation is further complicated by repeated contacts with the same individuals, such as in sexual partnerships, shared households, and other persistent social relationships. With repeated *vs* random contacts, individuals who already acquired or transmitted infection may continue to contact the same person, resulting in “inert” contacts — also called “wasted” or “post-transmission” contacts — and slower infection spread through the contact network *vs* without inert contacts [4]. Models of sexually transmitted infections like HIV — in which contacts reflect individual sex acts — must therefore accurately capture dynamics of sexual partnerships [3]. Specifically, such models must include patterns of who partners with whom, and some adjustment for inert sex acts (within partnerships where transmission has already occurred).

A previous systematic review of compartmental models of HIV transmission identified several different approaches to capturing sexual partnership dynamics within HIV force of infection equations [5]. Equations differed not only in which risk groups, partnership types, health states, and/or interventions were modelled, but also in which mathematical approximations of sexual partnership dynamics were used (see also [3,6]). Previous work comparing different modelling frameworks — *i*.*e*., compartmental *vs* pair-based *vs* individual-based models — has shown that such differences can influence key model outputs, such as inferred parameter values and projected intervention impacts [6–9]. However, no study has examined the differences that we identified among *compartmental* model force of infection equations.

Therefore, regarding modelling of HIV transmission via sexual partnerships in compartmental models, we sought to: critically review assumptions and limitations of prior approaches (§ 2), propose a new approach which overcomes several limitations of prior approaches (§ 3), and compare key model outputs under prior *vs* proposed approaches (§ 4).

## 2 Classic Approaches: Critical Review

The earliest HIV transmission models [10] were adapted from models of other sexually transmitted diseases, especially gonorrhea [11–13]. These early HIV transmission models did not explicitly model individual sex acts, but instead assumed an overall probability of transmission per partnership [14]. The per-partnership transmission assumption was initially justified via data suggesting that the probability of HIV transmission within partnerships increased quickly and then saturated [15]. This saturation phenomenon was later explained by heterogeneity in per-act probability of transmission — *i*.*e*., infectiousness (*e*.*g*., due to infection stage, etc.) and/or susceptibility (*e*.*g*., due to genital ulcer disease, etc.) [16–18]. As this heterogeneity was quantified [16] and explicitly incorporated into HIV transmission models [19], the probability of transmission was increasingly parameterized per act rather than per partnership.

The shift to per-act *vs* per-partnership parameterization highlighted a fundamental limitation of compartmental models: compartmental models cannot model individual partnerships, because each “compartment” reflects a group of individuals which is assumed to be homogeneous and memoryless [3]. Therefore, the dynamics of sexual partnerships must be modelled using average rates of partnership change and average characteristics of those partnerships. As a result, partnerships are effectively modelled as instantaneous, such that the cumulative risk of transmission per partnership is applied at the moment of partnership change [20]. This cumulative risk can be defined in terms of the average total numbers of sex acts per partnership, but the timing of specific sex acts or other events within partnerships cannot be captured in classic compartmental models. Further implications of this classic approach and alternate modelling frameworks which avoid this assumption are discussed below in Table 1, § 3 and B.2.3

**Table 1:** Summarized limitations of classic HIV force of infection approaches.

| **Model Assumption** | **Reality** |
|---|---|
| *Instantaneous Partnerships:* Individuals who recently ac-quired or transmitted infection are immediately at risk of onward transmission via the same partnership type by which they were infected | HIV incidence and prevalence are not directly proportional due to some prevalent infections being “trapped” in longer partnerships |
| *Aggregating Sex Acts:* Using Eqs. (6)–(7) to define an aver-age probability of transmission per partnership implicitly assumes that heterogeneity in sex acts is either within- or between-partnerships, and that present conditions (*e.g.*, levels of condom use, partner’s infection stage) remain fixed for the past/future partnership duration | Transmission risk per sex act likely varies both within and between partnerships, particularly for longer partnerships and during periods of rapid intervention scale-up |
| *Incidence Proportion:* If using Eq. (10), competing risks across multiple partnerships are aggregated to produce a probability of acquisition over a given time period Δ<sub>*t*</sub>, usually 1 year | Unless Δ<sub>*t*</sub> is matched to the model timestep, this approach “double-counts” competing risks already captured via loss of susceptibles over successive timesteps, disproportionately lowering incidence among higher risk groups |
| *1-Year Partnerships:* Many model parameterizations effec-tively imply that all individuals change partners, even main/spousal partners, at least once per year, on average | Some partnership types often last much longer than 1 year, trapping HIV infections transmitted therein |

Thus, over the last 3 decades, different force of infection equations have been designed for compartmental models which explicitly aggregate the risk of transmission across different numbers and types of sex acts, and likewise across different numbers and types of sexual partnerships. The remainder of this section reviews these equations and their assumptions in detail, walking step-wise through key elements.

### 2.1 Aggregating Sex Acts within a Partnership

First, to account for inert sex acts within ongoing partnerships, the per-partnership probability of transmission *B* was conceptualized as follows [21]. Let *A* denote the total number of sex acts in the partnership, and *β* denote the probability of transmission per act. For now, *β* is assumed to be equal (constant) for all acts. With equal *β*, the theoretical probability of *n* transmissions after *A* acts can be described by a binomial distribution:

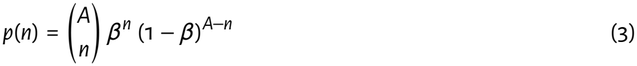

Since HIV acquisition can only occur once, the per-partnership probability of transmission *B* is defined via the probability of “escaping” infection after all *A* acts:^3^

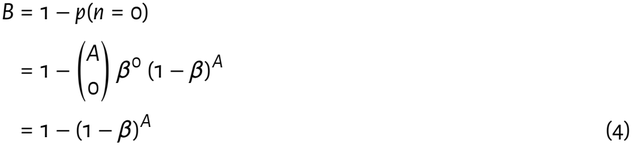

Although *B*(*A*) is monotonic increasing, the effective probability of transmission per act *B*/*A* decreases as the number of acts *A* increases because, on average, more and more acts are inert — *i*.*e*., occur after transmission. Figure 1a illustrates the shape of *B*(*A*) (red) and the corresponding effective probabilities of transmission per act *B*/*A* (tangent slopes) for a shorter (blue, fewer sex acts) *vs* longer (green, more sex acts) partnership. The expected proportion of inert sex acts in a partnership also increases with the per-act probability of transmission *β*, as follows (illustrated in Figure B.16):

**Figure 1:**
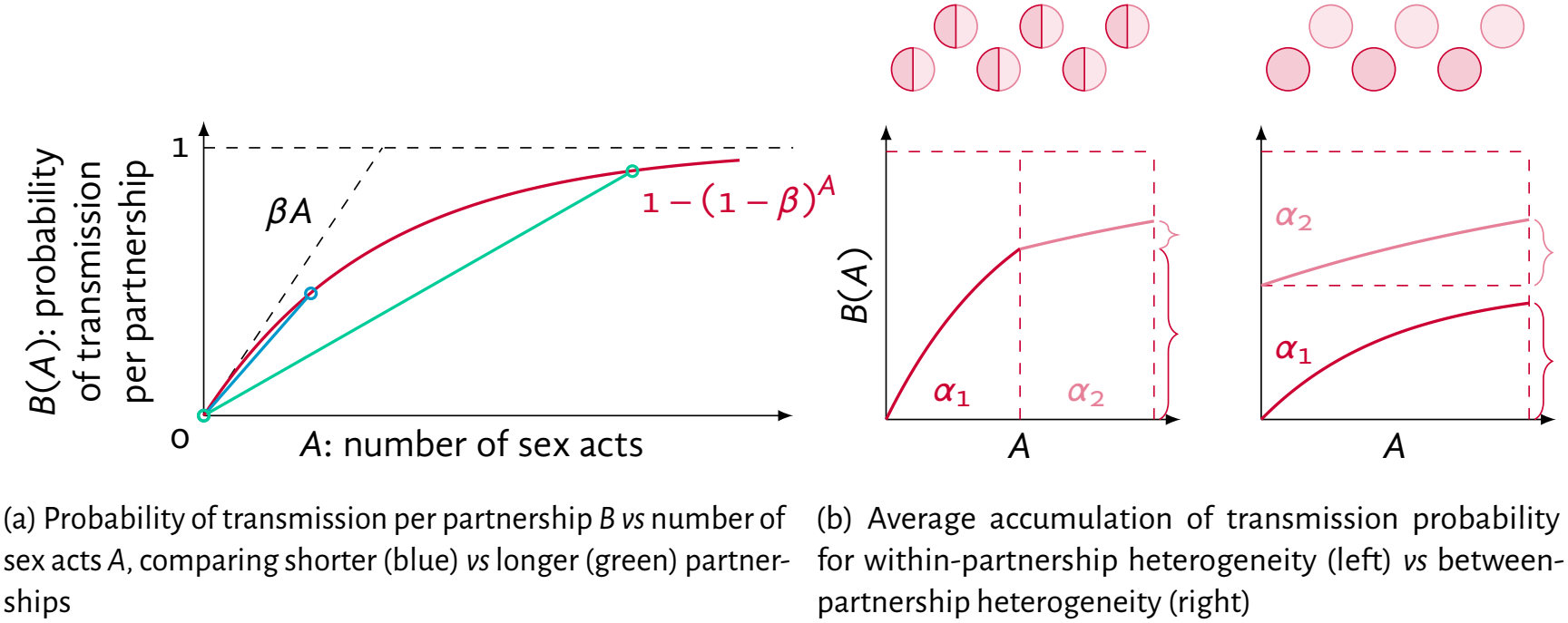
Per-partnership probability of transmission *vs* number of acts. *B*: probability of transmission per partnership; *β* : probability of transmission per act; *A*: total acts per partnership; *α* : fraction of total acts (within or between partnerships).

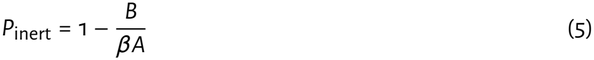

### 2.2 Heterogeneity in the Per-Act Probability of Transmission

As noted above, the per-act probability of transmission *β* is in fact heterogeneous, varying with factors like: HIV infection stage, genital ulcer disease, and condom use [18,22]. The next step in developing a force of infection equation is to extend Eq. (4) to allow heterogeneity in *β*. Let *β*_*f*_ denote the probability of transmission associated with a particular factor (or combination of factors) *f*, and let *α*_*f*_ denote the proportion of acts *A* in an average partnership having transmission probability *β*_*f*_ (thus Σ_*f*_ *α*_*f*_ = 1). There are two main approaches to aggregating *β*_*f*_, reflecting different interpretations of *α*_*f*_ :^4^

- **Within-Partnership Heterogeneity (WPH):** modelled partnerships are identical, but comprise heterogeneous acts — *α*_*f*_ denotes a proportion of acts in each partnership (Figure 1b left).

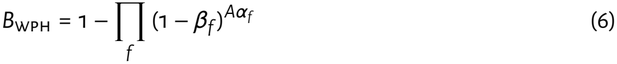
- **Between-Partnership Heterogeneity (BPH):** modelled partnerships are different, but each comprise identical acts — *α*_*f*_ denotes a proportion of partnerships (Figure 1b right).

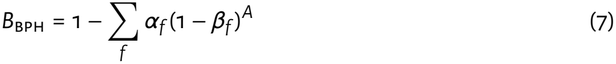

Figure 1b illustrates these approaches for a simple case with two factors. For WPH (left), each factor *f* marginally contributes to the probability of escaping infection in every partnership. For BPH (right), the overall probability of escaping infection is modelled as a weighted average across partnerships, each affected by a single factor *f*. Both approaches guarantee *B* < 1, but we can show that *B*_wph_ ≥ *B*_bph_ by the weighted AM-GM inequality (see § B.2.2) [23]. Intuitively, this inequality arises because any large probability of transmission *β*_*f*_ has disproportionate influence in Eq. (6), even for a small proportion of acts affected *α*_*f*_, whereas this influence is bounded by *α*_*f*_ in Eq. (7), as shown in Figure 1b.

The decision to use WPH *vs* BPH for aggregating specific types of heterogeneity in *β* should be driven by the factor(s) in question. To this end, it is possible to combine Eq. (6) and Eq. (7) as follows to aggregate both types of factors simultaneously:

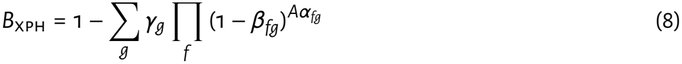

where: *f* denotes WPH factor(s), *g* denotes BPH factor(s), and *γ*_*g*_ replaces *α*_*f*_ for BPH factors. Then, for example, if it is known or assumed that “50% condom use” reflects 50% condom use in 100% of partnerships, sex acts with condoms *vs* without condoms should be aggregated as WPH, with *α*_*f*_ = 0.5. By contrast, heterogeneity in individual-level factors like infection stage or treatment status should be aggregated as BPH,^5^ with *γ*_*g*_ as the conditional prevalence of each stage/status *g* among infected partners. In fact, aggregating infection stage and treatment status is often deferred to the full force of infection equation (see § 2.3) using an equivalent form, but where *γ*_*g*_ is replaced by the unconditional prevalence of stage/status *g* among *all* partners.

### 2.3 Aggregating Partnerships

Although we considered between-partnership heterogeneity in § 2.2, the modelled per-partnership probability of transmission *B* still corresponds to a single average partnership. Some population groups may have multiple partners per unit time (usually year), possibly including different types of partnerships, or less than one partnership per year, on average. Thus, the next step in constructing the force of infection equation is to aggregate transmission risk across these various partnerships / exposures [21].

As in § 2.2, there are two main approaches to aggregating partnerships — indeed having similar equations to Eqs. (6) and (7):

- **Incidence Rate:** instantaneous rate of infection among susceptible individuals — transmission risks are additive; can have 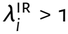.

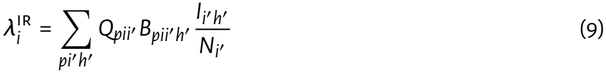

- **Incidence Proportion:** cumulative proportion of susceptible individuals infected over a period Δ_*t*_ — transmission risks are competing; can only have 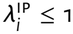.

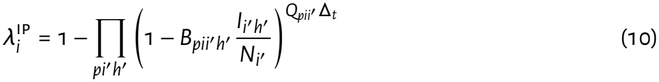

where: *Q*_*pii′*_ is the rate of type-*p* partnership change between groups *i* and *i*^′^,*B*_*pii′h′*_ is the average per-partnership probability of transmission from group/infection stage *i*^′^*h*^′^ to group *i*^′^ via partnership type *p*, and *I*_*i′h′*_/*N*_*i′*_ is the prevalence of infection stage *h*^′^ among group *i*^′^. Similar to within- *vs* between-partnership heterogeneity, we can show that *λ*^ir^ ≥ *λ*^ip^ (see § B.2.2).

The force of infection is a rate by definition [24]. Yet, in principle, incidence proportion could be more precise than incidence rate *over a given time period* Δ_*t*_. Since most models are now solved using numerical computation (rather than analytically), this period Δ_*t*_ could be matched to the timestep of the numerical solver.^6^ However, the added precision may be insignificant, because such timesteps should already be small.^7^ Moreover, some applications of incidence proportion have used a period of Δ_*t*_ = 1 year in the equation, but then applied the result as a rate over smaller timesteps. Such applications erroneously reduce transmission within each *current* timestep in anticipation of competing risks between partnerships across *future* timesteps. These competing risks are already captured via loss of susceptibles to infection over successive timesteps. While Δ_*t*_ = 1 year may be chosen to match common reporting periods for sexual behaviour data, this choice remains mathematically arbitrary, and often coincides with ignoring partnership dynamics beyond 1 year, as discussed below in § 2.4. Thus, unless the period Δ_*t*_ can be matched to the numerical solver timestep, incidence rate Eq. (9) should be preferred over incidence proportion Eq. (10).

### 2.4 Revisiting Partnership Duration

A final decision in constructing the force of infection equation relates to parameterization. In Eqs. (3)–(10), partnership durations *δ* are not explicitly modelled, but implied by the total numbers of sex acts per partnership *A*, and a presumed frequency of sex per partnership *F*, such that *A* = *Fδ*. By contrast, the partnership change rate *Q* is often directly informed by survey questions like “*How many different people have you had sex with in the past 12 months?*” As such, the lowest possible value among sexually active individuals could naively be taken as *Q* = 1 (per year). Then, if *Q* ≥ 1 is used in the model, the total sex acts per partnership can (and should) be reduced to reflect up to one year — *i*.*e*., *A* ≤ *F*, or effectively *δ* ≤ 1 year.

However, using change rate *Q* ≥ 1 and sex acts *A* ≤ *F* can overestimate transmission via longer (*δ* > 1 year) partnerships, because the proportion of inert sex acts is effectively underestimated. On the other hand, using the true slower change rate *Q* < 1 and larger number of sex acts *A* > *F* can delay transmission in longer partnerships, because inert sex acts which truly accumulate later in partnerships are modelled as an average proportion throughout the partnership (*i*.*e*., tangents *vs* curve in Figure 1). These dynamics are further explored in simulation experiments (§ 4.3).

Lastly, we note that partnership duration *δ* is further related to the average partnership change rate *Q* and the average number of current partners *K* by *Q* = *K*/*δ*. Thus, an alternate force of infection parameterization could specify the number of current partners *K* and the frequency of sex with each partner *F*. The overall rate of sex would be the same: *QA* = *KF*. In some ways, this *KF* parameterization is more intuitive, and it will be useful in our new force of infection approach (§ 3).

**Summary** To conclude, Table 1 summarizes the limitations of classic HIV force of infection approaches.

## 3 Proposed Approach: Effective Partnerships Adjustment

An approach to modelling HIV transmission via sexual partnerships that addresses the above limitations while remaining within the traditional compartmental framework would be useful. In this section, we develop and propose such an approach: the *Effective Partnerships Adjustment* (EPA).^8^ That is, this approach overcomes the main limitations of prior approaches described above, without changing to a pair-based or individual-based modelling framework [3].

### 3.1 Conceptual Development

As noted above, a core challenge of modelling HIV transmission via sexual partnerships is to account for inert sex acts. Any post-transmission partnership (where transmission has already occurred) is seroconcordant and thus “transmission ineffective”, and so should be removed from the force of infection. An illustrative scenario to highlight this issue is given in § B.2.4. Our fundamental insights is that: in a compartmental (non-pair-based) model, these post-transmission partnerships can be tracked as proportions of individuals, namely: all individuals who acquired infection *and* all individuals who transmitted infection, but have not yet changed partners. If some individuals have multiple concurrent partners, then these individuals should not be removed entirely, but their numbers of “effective partnerships” should be reduced by 1. If multiple types of partnerships are considered, then only the partnership type involved in transmission should be reduced. This adjustment to “effective partnerships” can then be applied until these individuals change partners — at a rate inversely related to the partnership duration: *δ*^−1^. However, during this period, these individuals can/should still be modelled to progress as usual through different stages of infection, treatment, etc.

Using this conceptual basis, we propose a new stratification of the modelled infected population, denoted 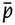. The base stratum 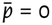 corresponds to no within-partnership transmission, or all “new” (potentially serodiscordant) partnerships. Other strata 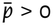 then correspond to post-transmission partnerships of type 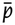. Figure 2 illustrates the new stratification together with a representative multi-stage infection stratification. Following infection, all individuals enter a stratum 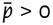 corresponding to the partnership type *p* by which they were infected. Thus, the rate of entry to this stratum among susceptibles is defined by the force of infection without aggregating across partnership types: *λ*_*p*_. Individuals may then transition from 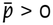 to 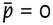 upon changing partnerships, at a rate 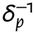 (this rate is an approximation, as discussed below in § 3.4). Finally, individuals may re-enter any stratum 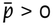 if they transmit infection via partnership type *p*. We denote the corresponding rate as 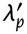, representing the per-person rate of *transmission*, not *acquisition* as in *λ*_*p*_. This rate 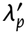 is not defined or needed in classic approaches, but we develop the necessary equations below in § 3.2. The issue of multiple concurrent post-transmission partnerships is discussed in § 3.3, and limitations of this approach are discussed in 3.4.

**Figure 2:**
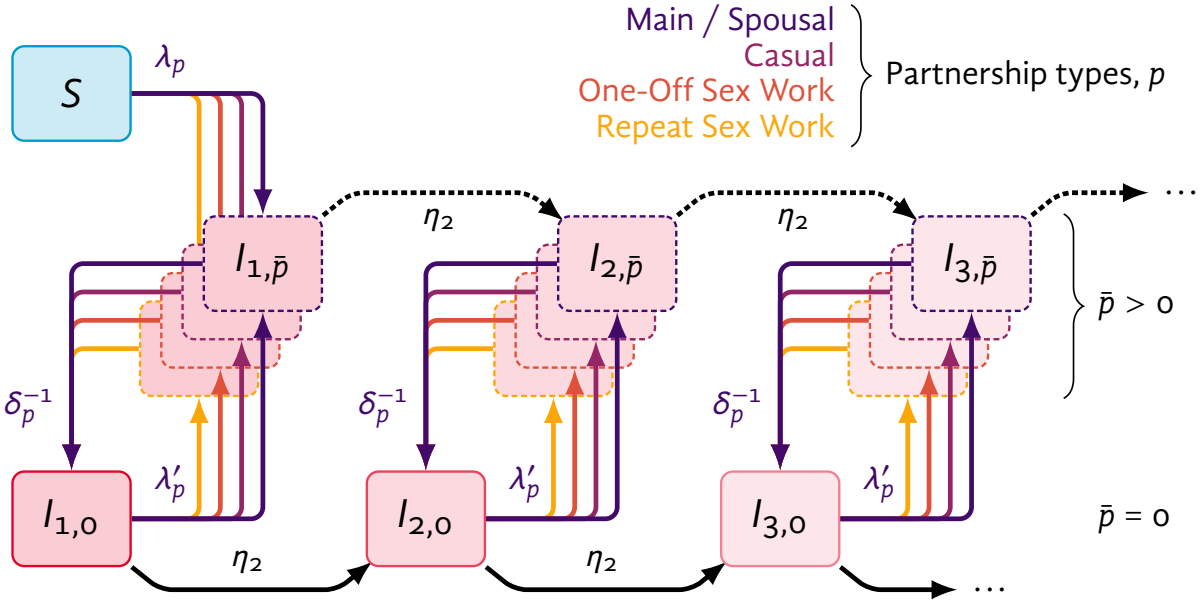
Modelled states in the *Effective Partnerships Adjustment* (EPA) approach: illustrative stages of infection and a new stratification 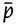 to track the proportions of individuals in post-transmission partnerships of each type. *S*: susceptible; 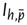 : infectious in stage *h* and partnership state 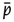; 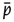: new stratification, where 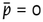 reflects no within-partnership transmission (all “new” partners), and 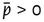 reflects post-transmission type-*p* partnerships; *p*: partnership type; *λ*: force of infection per susceptible; *λ*^′^: force of infection per infectious; *η*: rate of progression between infection stages; *δ*: partnership duration.

### 3.2 Equations

Since partnership duration is now considered separately and explicitly, we need not define any per-partnership probability of transmission *B*. Rather, we define the force of infection to directly include the frequency of sex per partnership *F* and probability of transmission per sex act *β*. However, mixing is slightly more complicated than before, since we need to account for the number of “effective partnerships”. In addition, we focus on the numbers of current partners *K*, rather than rates of partnership formation *Q*.

Let *M*_*pii′*_ be the total (population-level, not per-person) number of type-*p* partnerships between risk groups *i* and *i*^′^. This “mixing matrix” *M*_*pii′*_ can be defined in several ways (*e*.*g*., § A.2.16), based on the total numbers of “effective partnerships” among each group: *M*_*pi*_, *M*_*pi′*_, plus some parameter(s) specifying mixing patterns. Working backwards, we start by defining *M*_*pi*_ (and likewise *M*_*pi′*_ ) via the sum across health statuses — *i*.*e*., susceptible and different stages of infection *h*:

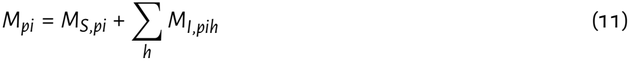

We define the total numbers of partnerships among susceptible individuals as:

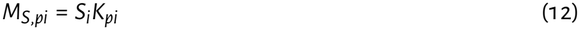

and likewise for individuals in infection stage *h* as:

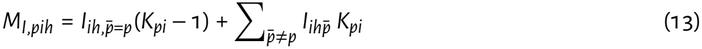

This Eq. (13) is the key equation whereby the numbers of “effective type-*p* partnerships” among individuals in stratum 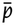 are reduced by 1. The implications for mixing among risk groups are discussed below in § 3.4. Next, we define the total (population-level, not per-person) rate of transmission from group *i*^′^ and infection stage *h*^′^ to group *i* via type-*p* partnerships as:

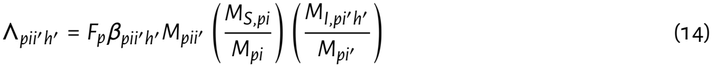

where the two fractions represent the proportions of all type-*p* partnerships *M*_*pii′*_ that are formed between susceptible individuals from group *i* (*M*_*S,pi*_) and infectious individuals in group/infection stage *i*^′^*h*^′^ (*M*_*I,pi′h′*_). The per-person transmission rates to group *i*, and from group *i*^′^*h*^′^ (Figure 2) can then be defined as:

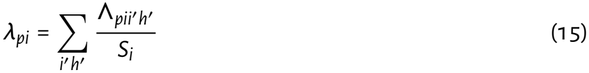

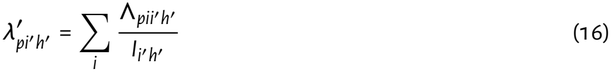

For the purposes of solving the model, we can skip division by *S*_*i*_ and *I*_*i′h′*_ in Eqs. (15) and (16), since 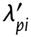and 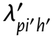are immediately multiplied by *S*_*i*_ and *I*_*i′h′*_, respectively, in the system of differential equations — *i*.*e*., we need total, not per-person, rates of transmission anyway.

Finally, and to reiterate from above, infected individuals in stratum 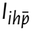 are assumed to form new partnerships at a rate 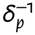, and thereby transition to stratum 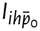 (“all new partners”); and otherwise transition between infection stages, cascade of care, activity groups, etc. as usual, as illustrated in Figure 2.

### 3.3 Transmission via Multiple Partnerships

In the proposed EPA approach, we do not explicitly model the proportions of infected individuals who recently acquired and/or transmitted infection via two partnerships of the same type or two different partnership types. To do so, the required size of the new dimension 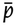 would be at least 2^*P*^, not *P* + 1, where *P* is the number of different partnership types modelled. For transmission via three different partnerships, the required size would be at least 3^*P*^, and so on. Indeed, this exponential relationship is related to the challenge of specifying all possible combinations of partnership states in pair-based models [26]. However, under frequentist assumptions, we can equivalently model two transmissions by one individual as one transmission each by two individuals. Thus, we can transfer two individuals from 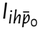 to 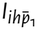and 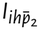 (one each) under the proposed *P* + 1 stratification, instead of just one individual from 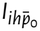 to 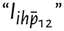 under an exponential (*x*^*P*^) stratification.

In fact,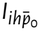 can be *negative* (but only for 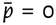), because the dimension 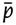 is only relevant to Eq. (13); in all other contexts and equations, we use 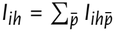, which must be positive as usual. Moreover, we can also have 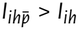, provided that:

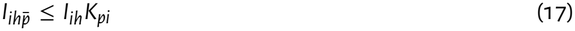

reflecting the situation where > 100% of *I*_*ih*_ have recently acquired and/or transmitted infection via at least one type-*p* partnership, or > 50% via at least two partnerships, etc. This situation can therefore only arise in the context of multiple concurrent type-*p* partnerships: *K*_*pi*_ > 1. If 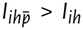, then 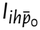 *must* be negative, but we can show that Eq. (13) still yields the correct value of *M*_*I,pih*_. With this perspective, the constraint in Eq. (17) may be more intuitive: we cannot “remove” more than the total number of current partnerships. This constraint should also be easy to guarantee for a small enough timesteps, because in Eq. (13), *M*_*I,pih*_ approaches zero as 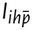 approaches *I*_*ih*_*K*_*pi*_ — i.e. all type-*p* partnerships become seroconcordant-infected, and no more transmission can occur via these partnerships until partners change.

### 3.4 Limitations

There are two key limitations of the EPA approach, concerning partnership durations and mixing between risk groups. First, the mean duration of type-*p* partnerships *δ*_*p*_ actually defines an upper bound on the appropriate duration in stratum 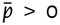, because transmission does not occur immediately within a given partnership. However, modelling the expected timing of transmission within the partnership, *e*.*g*., as a proportion of the total partnership duration *δ*_*p*_, requires the same aggregation over past/future sex acts we sought to avoid. Instead, here *δ*_*p*_ can be conceptualized and parameterized as the mean time between transmission and partnership change. Second, while the proposed stratification 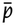 allows us to track the fraction of type-*p* partnerships among individuals in risk group *i* where transmission has already occurred, we do *not* track the partners’ risk groups or health statuses *i*^′^*h*^′^. To do so, we would need more stratifications 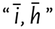, analogous to 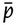. This is similar to the challenge of specifying all possible combinations of partnership states in pair-based models [26]. Thus, we lose information on which specific risk group / health status combinations (*i, i*^′^*h*^′^) experienced transmission via partnership type *p* — specifically when summing across *i* and *i*^′^*h*^′^ in Eqs. (15) and (16). Instead, the missing partnerships are distributed proportionally with respect to *i, i*^′^*h*^′^.

### 3.5 Transmission-Driven Seroconcordance

A final benefit of the EPA approach is that we can quantify the proportion of partnerships that are seroconcordant due to prior transmission within the partnership. We call these partnerships “transmission-driven seroconcordant” to distinguish them from seroconcordant partnerships *newly* formed by chance or due to serosorting [27,28] among two previously infected individuals. For this proportion, the numerator is the population size of stratum 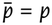, while the denominator could be the total number of type-*p* partnerships among (a) all individuals, or (b) infected individuals only:

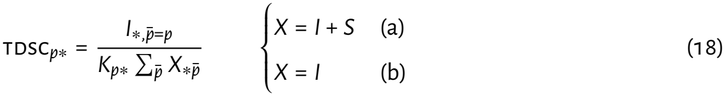

where ∗ could specify any subset of the population defined by modelled strata — *e*.*g*., sex, activity group, HIV state, etc. While denominator (a) may be interesting conceptually, denominator (b) can be more directly interpreted as an approximate relative reduction in onward transmission risk among infected individuals due to infections trapped within partnerships. The actual total reduction would be weighted by the probability of transmission per sex act, sex frequency, etc. We also note that a single post-transmission partnership will be “double-counted” in the numerator of Eq. (18), because both infected individuals cannot transmit via this partnership.

## 4 Experiments

In this section, we present three experiments (methods and results) to highlight differences among the various classic and newly proposed EPA approaches to modelling HIV transmission via sexual partnerships. Specifically: § 4.1 and 4.2 examine how the calculated per-partnership probability of transmission *B* differs under assumptions of: within- *vs* between-partnership heterogeneity in the per-act probability of transmission *β*, and 1-year *vs* complete partnership durations *δ*. Then, § 4.3 explores differences in transmission model outputs among the force of infection equations from § 2 and 3. In many transmission models, a justification for choosing a specific force of infection approach is rarely given [5]. Thus, this section aims to illustrate potential implications of these choices, to support future use and justification for selecting a given approach.

### 4.1 Within- *vs* Between-Partnership Heterogeneity

For computing an average per-partnership probability of transmission *B*, § 2.2 clarified the interpretations of Eq. (6) *vs* Eq. (7) as modelling within-partnership heterogeneity (WPH) *vs* between-partnership heterogeneity (BPH), respectively. As shown in § B.2.2, *B*_wph_ ≥ *B*_bph_. Here we explore under what conditions the ratio *B*_wph_ / *B*_bph_ is maximized — *i*.*e*., when does the choice of approach matter most.

For simplicity, we considered a single illustrative factor affecting *α* ∈ [0, 1] proportion of sex acts (1 – *α* are unaffected), with relative probability of transmission *R* ∈ [0.01, 10]. We then computed *B*_wph_ and *B*_bph_ for *A* ∈ [1, 1000] total sex acts, using a base per-act probability of transmission *β* = 0.34% as a representative value for HIV [18].

Figure 3 illustrates four 2-dimensional cross sections of *B*(*R, α, A*) under WPH *vs* BPH, and the ratio *B*_wph_/*B*_bph_ — the cross sections were at: *A* = 32, *α* = 0.5, *R* = 0.1, and *R* = 5. Based on these results, the difference between approaches can be summarized as: negligible for *A* < 10, and small for *A* < 100; increasing as *R* gets farther from 1 (*R* → 0 or *R* → ∞); and maximized by specific values of (*α, A*) for a given *R*, including 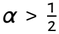 for *R* < 1, and 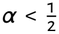 for *R* > 1. The specific values of (*α, A*) which maximize the difference between approaches for a given *R* and *β* create a continuous curve (Figure 4), which slowly tends towards *α* → 1, *A* → ∞ as *R* → 0, and *α* → 0, *A* → 0 as *R* → ∞. The curve is sigmoidal for log-transformed *A*, and shifts left with increasing *β*. We did not derive an analytical expression for this curve, but it should be possible to do so. In the context of HIV, the difference between approaches would thus be larger for protective factors (*e*.*g*., condoms) affecting most of a large number of sex acts (*α* > 1000); and larger for risk-increasing factors (*e*.*g*., anal sex) affecting a minority of a moderate number of sex acts (*α* ≈ 100).

**Figure 3:**
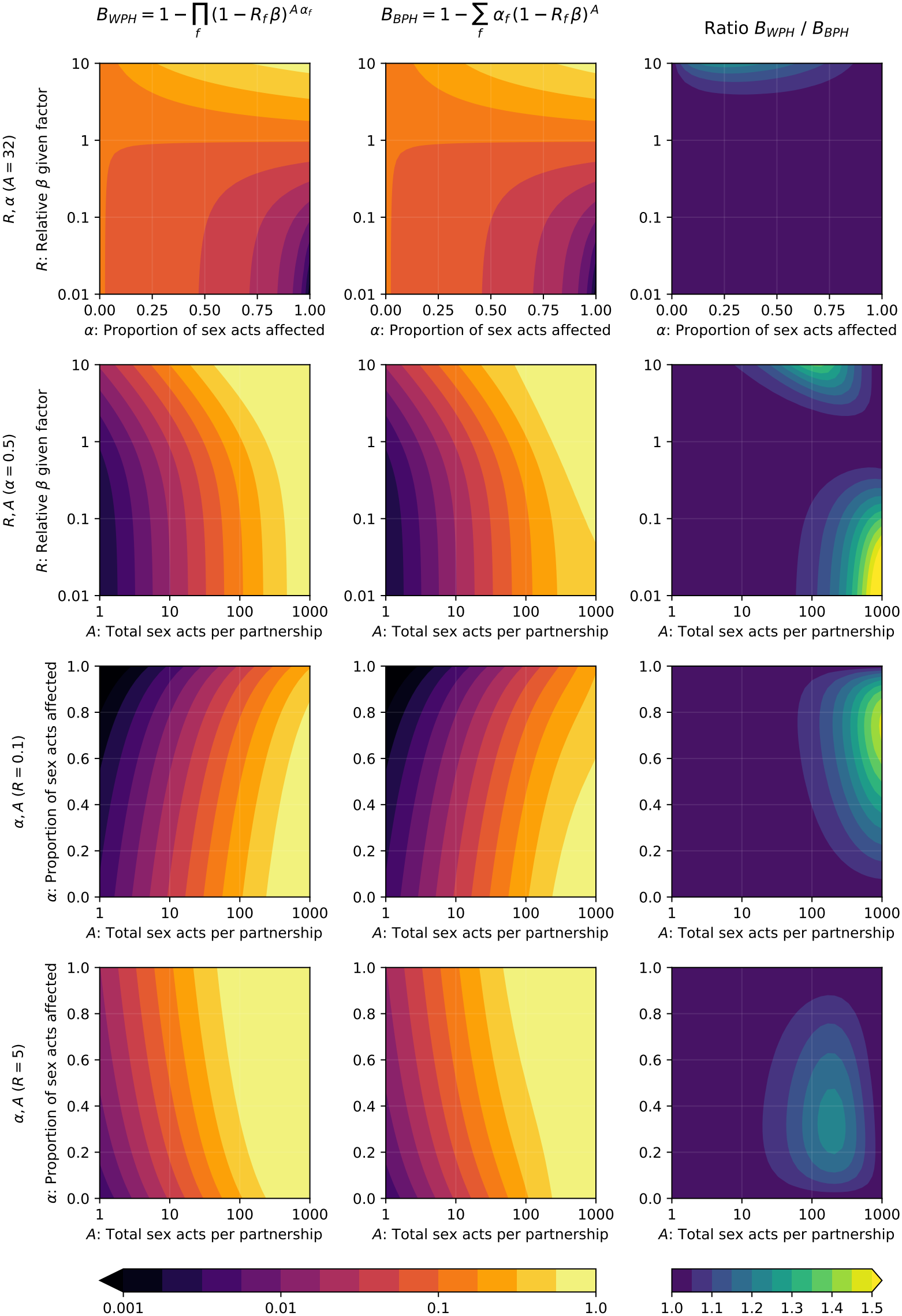
Average per-partnership probability of transmission *B* given heterogeneity in the per-act probability of transmission *β* within *vs* between partnerships. *B*: probability of transmission per partnership (log scale colourmap); *β* = 0.34%: base probability of transmission per sex act (fixed) [18]; *A*: total sex acts per partnership (log scale); *α* : proportion of sex acts affected by factor (linear scale); *R*: relative *β* given factor (log scale); WPH: within-partnership heterogeneity; BPH: between-partnership heterogeneity.

**Figure 4:**
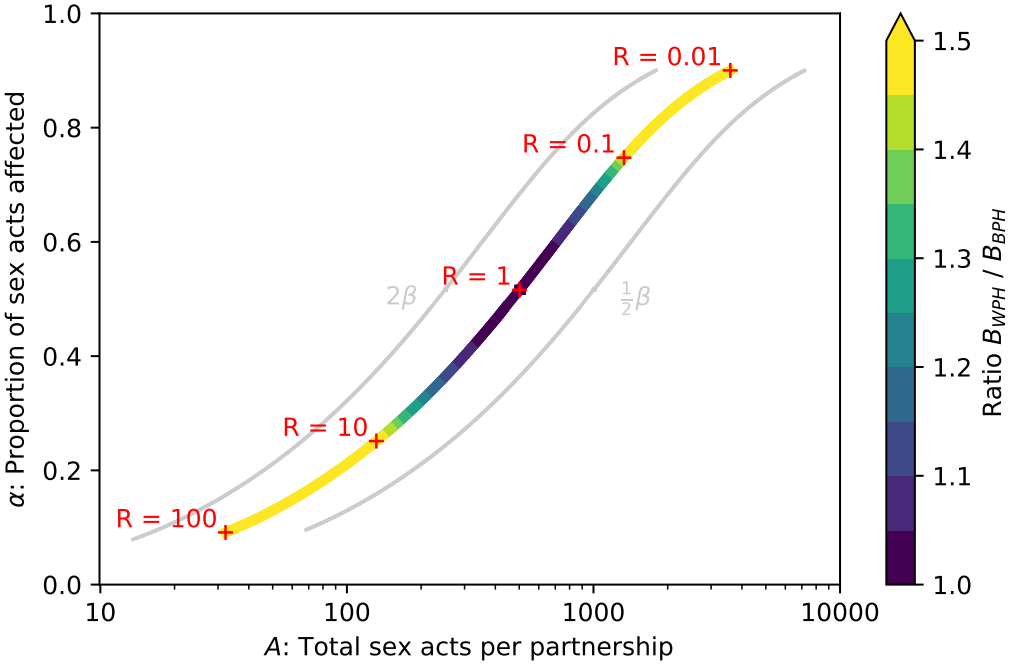
Parameter values (*α, A*) which maximize the ratio between the average per-partnership probability of transmission given within- *vs* between-partnership heterogeneity. *β* = 0.34%: probability of transmission per sex act (fixed) [18]; *A*: total sex acts per partnership (log scale); *α* : proportion of sex acts affected by factor (linear scale); *R*: relative *β* given factor (log scale); gray lines denote equivalent contours for 2*β* and 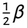.

### 4.2 Partnership Durations

As described in § 2.3, multiple prior models have implicitly assumed a maximum partnership duration *δ* ≤ 1 year. As such, the adjustment for inert sex acts Eq. (4) would have reduced effect. This reduction can be quantified via the effective probability of transmission per sex act *β*^′^ (tangent slopes in Figure 1a) defined as:

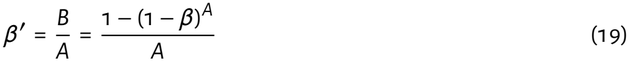

Figure 5 illustrates the 1-year 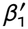 *vs* true-duration 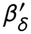, for different partnership durations *δ* ∈ [1, 30] year and sex frequencies *F* ∈ [1, 180] per year. Assuming *δ* ≤ 1 can considerably increase the modelled rate of transmission for partnerships with *F* ≥ 52 (*i*.*e*., weekly) and a true duration *δ* ≥ 5 years, including up to *8-fold* difference with *F* ≈ 100 per year and *δ* ≈ 30 years. This suggests that prior models using *δ* ≤ 1 could have substantially overestimated the relative contribution of longer partnerships with frequent sex — including main/spousal partnerships — to overall transmission, as further evidenced below in § 4.3.

**Figure 5:**
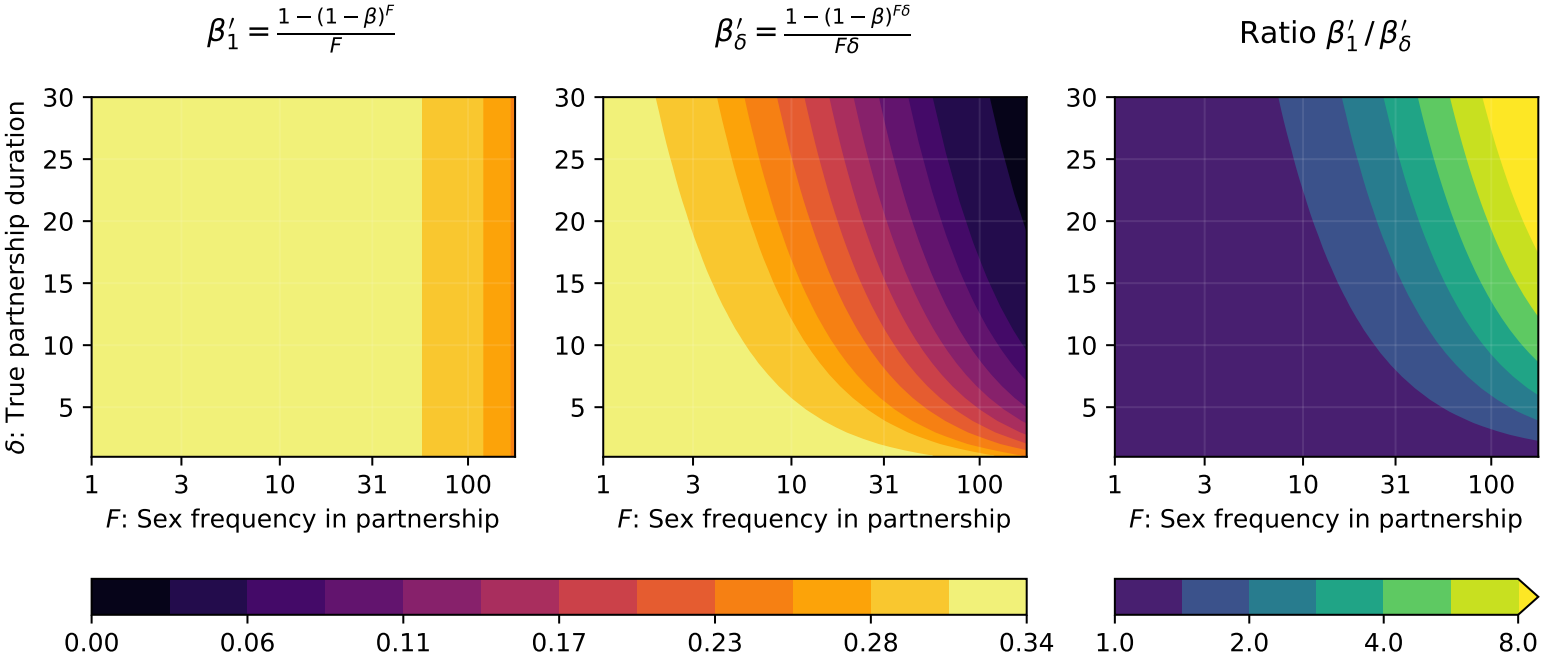
Effective probability of transmission per sex act over 1 year *vs* total partnership duration. *β* = 0.34%: probability of transmission per sex act (fixed) [18]; *F*: frequency of sex per partnership (per year, log scale); *δ*: partnership duration (years, linear scale); 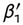, 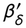 : effective probability of transmission per sex act, for 1 year *vs* total partnership duration, respectively.

### 4.3 Comparing Approaches in a Transmission Model

Next, we sought to explore how different approaches to modelling and parameterizing the force of infection equation influence key outputs from a full transmission model. We focused on two aspects of classic approaches: whether or not partnership durations are effectively capped at 1 year (§ 2.4), and whether incidence is aggregated across partnerships as a rate *vs* proportion (§ 2.3). Thus, we considered 3 classic approaches: *Classic Rate-Duration* (crd), *Classic Rate-1-Year* (cry), and *Classic Proportion-1-Year* (cpy), plus the *Effective Partnerships Adjustment* (epa) approach proposed in § 3. Among these 4 approaches (Table 2), we aimed to characterize:

**Table 2:** Compared approaches to modelling HIV transmission via sexual partnerships.

| ID | Name | Key Eqs. | Key Parameters |
|---|---|---|---|
| CRD | *Classic Rate-Duration* | (7), (9) | *A*, *Q* |
| CRY | *Classic Rate-1-Year* | (7), (9) | *A*<sub>1</sub>, *Q*<sub>1</sub> |
| CPY | *Classic Proportion-1-Year* | (7), (10) | *A*<sub>1</sub>, *Q*<sub>1</sub> |
| EPA | *Effective Partnerships Adjustment* | (11)–(16) | *K*, *F*, *δ* |

*K*: number of current partners; *F*: frequency of sex per partnership; *δ*: partnership duration; *A* = *Fδ*: total sex acts per partnership; *Q* = *K*/*δ*: partnership formation rate; *A*<sub>1</sub> = *Fδ*<sub>1</sub>, *Q*<sub>1</sub> = *K*/*δ*<sub>1</sub>, where *δ*<sub>1</sub> = min (*δ*, 1).

1. fundamental differences in transmission dynamics under each approach
2. differences in model-estimated prevention priorities under each approach

For aim 1, we compared group-specific HIV incidence using *equal* model parameters across approaches. While the specific parameters required by each approach are slightly different, we derived these parameters from a consistent set of “upstream” parameters as described below. For aim 2, we compared selected transmission population attributable fractions (TPAFs, details below) using *approach-specific* (*i*.*e*., recalibrated) model parameters. Since applied models are usually calibrated to a given context, aim 2 thus provides a realistic comparison of how prevention priorities could differ when informed by distinct models using each approach.

#### Eswatini HIV Transmission Model

We integrated each approach within an existing compartmental model of heterosexual HIV transmission in Eswatini [29] (full details in Appendix A). Briefly, the model includes: 2 sexes, 4 levels of sexual activity (including female sex workers [FSW] and their clients) and 4 partnership types (Figure A.1a): main/spousal (14–19 years long, lowest condom use), casual (3–18 months, moderate condom use), one-off sex work (1 sex act, highest condom use), and repeat sex work (2–12 months, high condom use). The model also includes 5 stages of HIV infection (Figure A.1b) and 5 stages of the HIV treatment cascade (Figure A.1c), plus anal *vs* vaginal sex, male circumcision, and genital ulcer disease, with differences over time and/or risk groups.

#### Equal & Approach-Specific Parameters

We calibrated the model separately under each approach using an adapted version of Incremental Mixture Importance Sampling (IMIS) [30] (full details in § A.3) yielding 1000 model fits (parameter sets) per approach. For all approaches, we directly specified or sampled the following “upstream parameters”: mean numbers of reported partners *x* per person for a given recall period (*ω*: 12 months for main/spousal and casual; 1 month for one-off and repeat sex work; details in § A.2.13), partnership durations *δ* (see § A.2.15), and sex frequencies per partnership *F* (see § A.2.14). Then, we derived the required “downstream parameters” for each approach — *i*.*e*., *K, F*, and *δ* for epa; *Q* and *A* for crd, cry, and cpy — as shown in Figure 6. For aim 2 we used *equal* upstream parameters from epa model fits, while for aim 1 we used *approach-specific* parameters.

**Figure 6:**
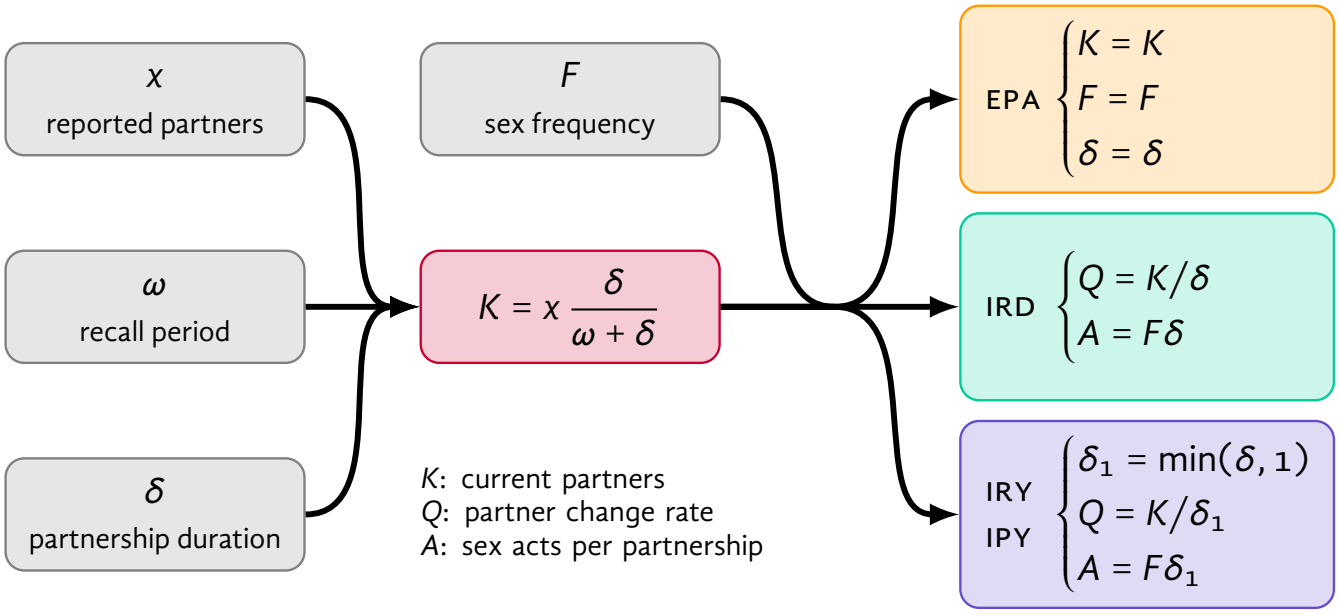
Flow chart for deriving model parameters for each force of infection approach from a consistent set of upstream parameters. Table 2 gives approach definitions. See [32] for *K* equation.

Appendix B.1 provides detailed results of model calibration under the epa approach. Appendix B.2.5 provides selected results of model calibration under all 4 approaches, including Figures B.21–B.24 which illustrate model-estimated HIV prevalence, incidence, and ratios thereof *vs* calibration targets under each approach. Model fits under each approach were qualitatively similar, though overall log-likelihoods were highest under cpy and lowest under cry (Figure B.19). Most posterior parameter distributions also differed significantly among approaches (rank score test [31], Figure B.20).

#### 4.3.1 Transmission Dynamics using Equal Parameters

Figure 7 illustrates HIV incidence among FSW, clients, and everybody else (“lower risk”) under each approach using equal parameters. Specifically, Figure 7a illustrates incidence per person-year (epa repeated across panels for comparison) and Figure 7b illustrates relative differences *vs* the epa approach. We made the following observations and hypothesized explanations.

**Figure 7:**
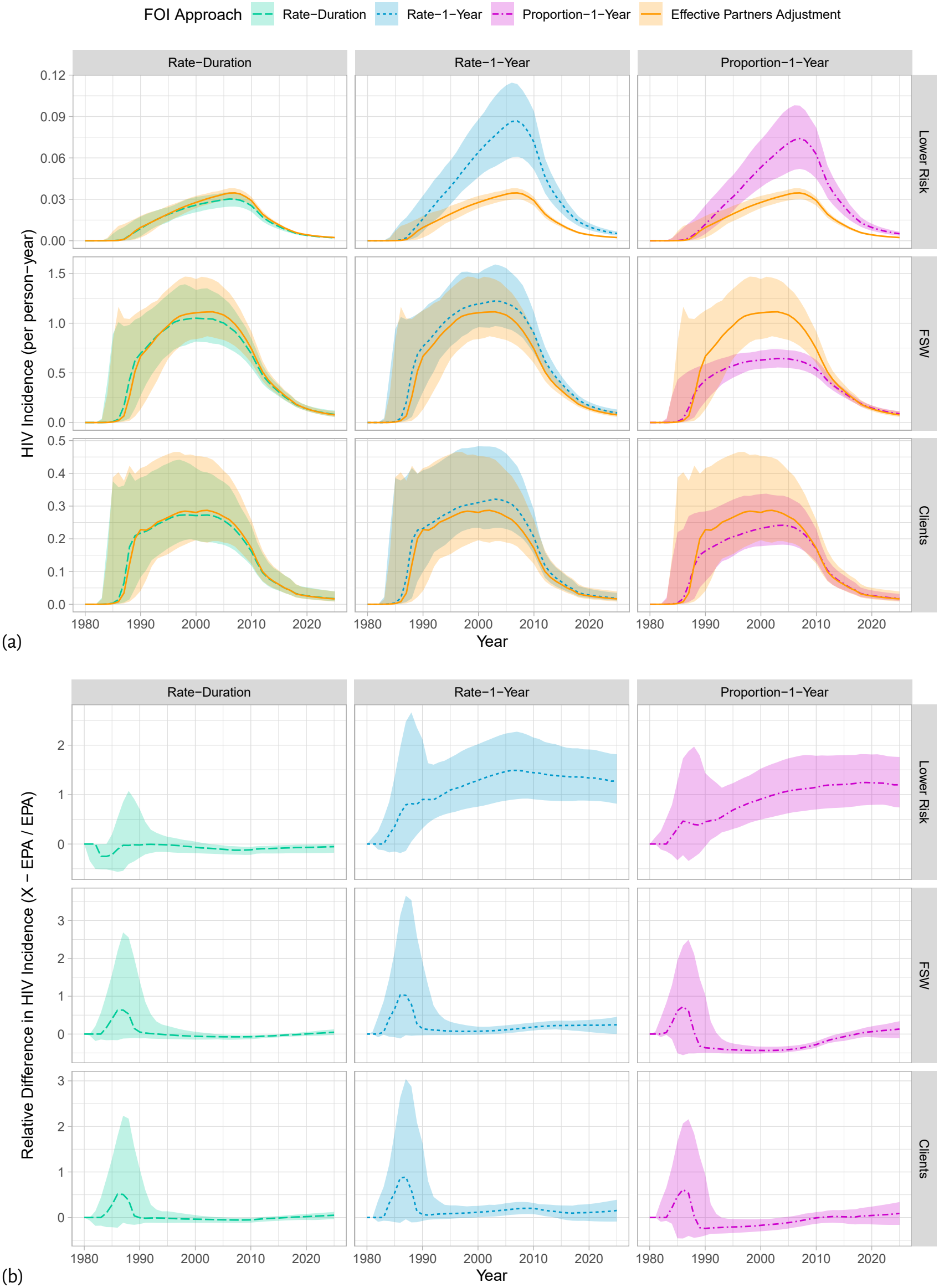
HIV incidence among selected risk groups, estimated under different classic force of infection approaches (colours) *vs* the *Effective Partnerships Adjustment* approach using equal model parameters. Table 2 gives approach definitions; (a) absolute incidence; (b) relative differences: (cxx_*k*_ – epa_*k*_)/epa_*k*_ for parameter set *k*; FSW: female sex workers; Clients: of FSW; All Others: all women and men not involved in sex work; ribbon and curve: range and median of model fits.

First, incidence among lower risk groups was generally much higher under 1-year approaches (cry, cpy). Underestimation of inert sex acts under these approaches disproportionately increases transmission via main/spousal partnerships, allowing more transmission to/from lower risk individuals, including a positive feedback loop via increasing HIV prevalence among lower risk individuals given like-with-like mixing (see § A.2.16.2). Second, incidence differences between the 1-year approaches (cry, cpy) and epa generally grew over time. The epa approach explicitly models the accumulation of transmission-driven seroconcordant partnerships (Figure B.11) wherein all sex acts are inert. Thus, by underestimating inert sex acts throughout the epidemic, the 1-year approaches are initially less biased *vs* epa, but later overestimate incidence. Third, incidence among FSW and clients was lower under the “incidence proportion” approach (cpy). Incidence proportion Eq. (10) treats all transmission risks as competing, and notably forces incidence *λ*^ip^ ≤ 1, disproportionately reducing incidence among those at highest risk. Finally, incidence under the full-duration approach (crd) was consistently similar to epa. Complete accounting of inert sex acts under this approach effectively delays transmission in longer partnership types, but with limited impact on overall dynamics because shorter partnerships contribute the majority of new infections, especially during epidemic growth.

Figure B.25 further illustrates the proportions of modelled yearly HIV infections transmitted via different partnership types under each approach using equal parameters (top) and approach-specific parameters for comparison (bottom). For equal parameters, the 1-year approaches (cry, cpy) featured the greatest proportions of transmission via main/spousal partnerships, and the least via sex work. By contrast, the full-duration approach (crd) featured the smallest proportions transmitted via main/spousal partnerships, and the most via sex work. The distribution under epa was in between these two extremes, but overall closer to crd.

#### 4.3.2 Prevention Priorities using Approach-Specific Parameters

Many models applied to assess HIV prevention priorities model specific intervention scenarios. However, these context-specific intervention details require additional analyses and/or assumptions, and only explore a subset of the modelled transmission pathways. By contrast, the TPAF reflects an “intervention agnostic” measure of how any given transmission pathway contributes to transmission overall. TPAFs are an extension of classic PAFs which additionally capture the downstream infections averted by preventing upstream infections [33]. The TPAF among population *j* of transmission pathway *k* is defined as the relative difference in cumulative infections Ω among *j* since a given time *t*_0_ with *vs* without transmission via *k*:

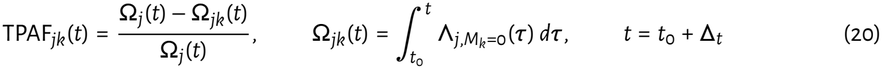

Thus, TPAFs reflect hypothetical interventions with perfect prevention, ignoring practical implementation challenges associated with any real intervention. Like classic PAFs, TPAFs can sum to more than 100% [34,35].

We computed TPAFs among the population overall (*j*) for 6 transmission pathways (*k*): transmission from FSW, clients, and everybody else (“lower risk”); and transmission via main/spousal, casual, and sex work (one-off and repeat combined) partnership types. We computed 3-year TPAFs for each pathway after recalibration under each of the 4 force of infection approaches, starting in *t*_0_ = 1990, 2000, 2010, and 2020 (96 total TPAFs). We implemented scenarios without transmission via a given pathway using a boolean “mask” applied to the mixing matrix *M*_*pii′*_, *after* resolving the values per § A.2.16, such that mixing patterns were not affected.

Figure 8 illustrates the 3-year TPAFs for the 6 transmission pathways explored. Trends in TPAFs across risk groups and approaches were similar for 1- and 10-year time horizons (results not shown). As *t*_0_ increased from 1990 through 2010, TPAFs generally decreased for FSW, clients, and sex work overall, and increased for lower risk groups, main/spousal and casual partnerships; these trends then reversed in 2020. Such trends are consistent with prior work showing that TPAFs of key populations are typically large at first, decrease in widespread HIV epidemics, and are anticipated to increase again as incidence declines [36–40].

**Figure 8:**
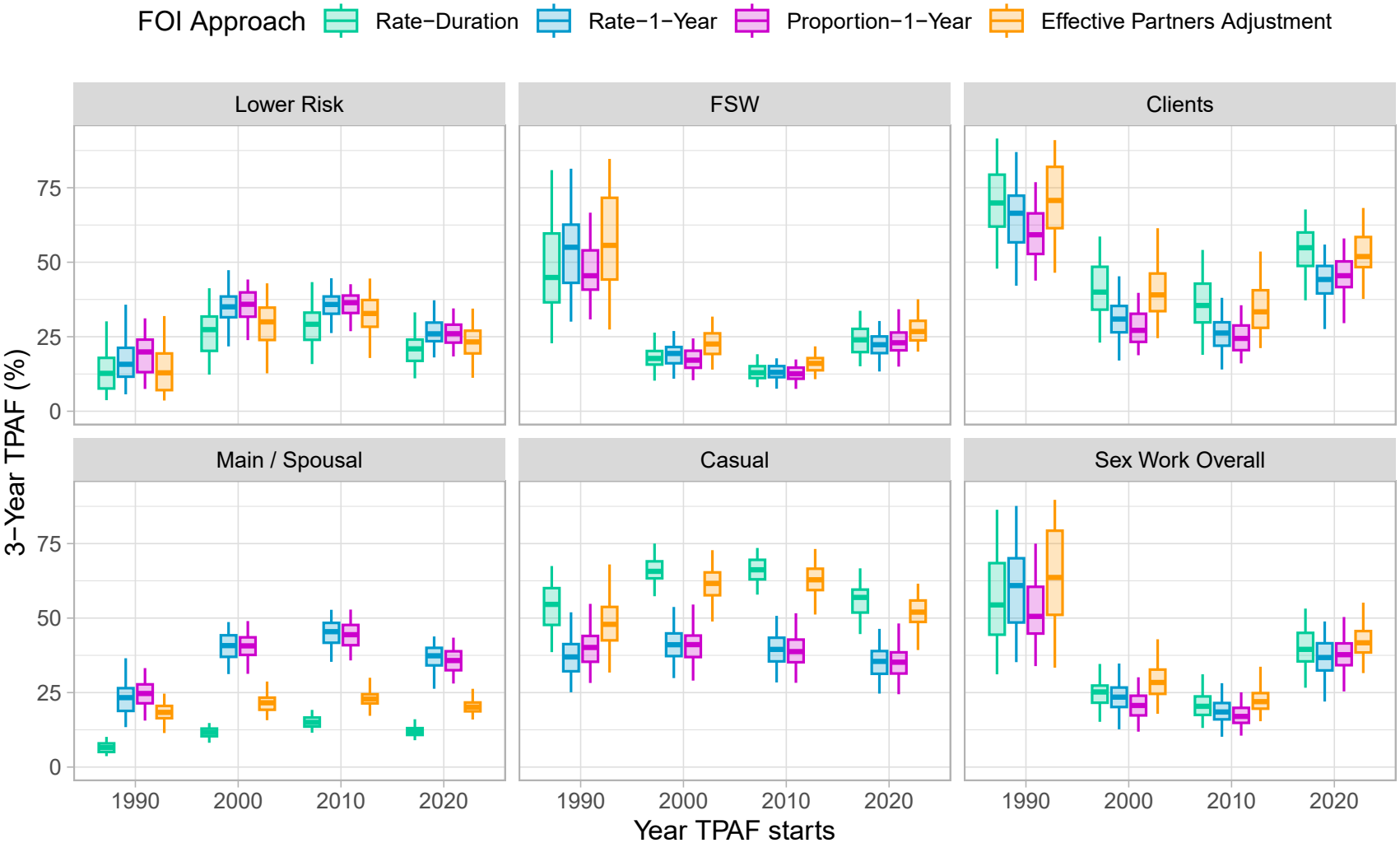
3-Year TPAFs of transmission from different risk groups (top row) and via different partnership types (bottom row) starting from different *t*_0_ (x-axis), estimated under different force of infection approaches (colours) Table 2 gives approach definitions; TPAF: transmission population attributable fraction, § 4.3.2; whiskers, boxes, and midlines: 95% CI, 50% CI, median of model fits.

Differences in TPAFs across force of infection approaches were largest for main/spousal partnerships, with TPAFs under the 1-year approaches (cry, cpy) significantly larger than under the full-duration approach (crd). Main/spousal TPAFs under epa were similar to cry and cpy in 1990, but tended closer to crd from 2000 onward. These trends reflect that fact that only epa captures a growing proportion of inert sex acts over time, whereas cry and cpy effectively estimate a small static proportion, while crd estimates a large static proportion. Relative differences across approaches in lower risk population TPAFs were similar (but less pronounced) to main/spousal partnership TPAFs, while casual partnership and client population TPAFs were opposite (but also less pronounced); TPAFs for FSW and sex work overall were similar across approaches.

In general, we observed TPAF differences across approaches in the absence of pathway-specific calibration targets. For example, model recalibration under each approach to HIV incidence and prevalence targets for FSW (§ A.3.2) induced compensatory shifts in posterior parameter distributions (Figure B.20) which counteracted the innate differences in transmission via sex work under each approach. By contrast, none of the available calibration targets directly inform the relative contribution of main/spousal *vs* casual partnerships to overall transmission (and our model parameterization allows all risk groups to form both types), so innate differences between approaches directly shape differences in TPAFs. Similarly, we assumed that calibration targets for men reporting 2+ sexual partners in the past 12 months reflected a mixture of clients and non-clients (Tables A.6–A.9), hence persistent TPAF differences for lower risk and client populations as well.

## 5 Discussion

Compartmental models of HIV transmission continue to guide the epidemic response through projection of resource needs and analysis of intervention scenarios. Here we have critically reviewed the origins, assumptions, and limitations of classic force of infection approaches used in such models. In so doing, we formalized distinctions between: within- *vs* between-partnership heterogeneity when calculating the average probability of transmission per partnership; risk per partnership *vs* per partnership-year when adjusting for inert (post-transmission) sex acts; and incidence rate *vs* incidence proportion when aggregating risk across multiple partnerships. We also proposed a new approach: the *Effective Partnerships Adjustment* (EPA), which can overcome some of the limitations of classic approaches without the need to change modelling frameworks. Finally, through model comparison experiments, we showed that approaches based on risk per partnership-year (*vs* total partnership duration) can substantially overestimate the relative contribution of longer *vs* shorter partnerships to overall transmission, even after recalibrating the model under each approach.

The review by Rao et al. [3] summarized modelling frameworks that have been used to approximate partnership dynamics for modelling sexually transmitted infections (see also § B.2.3 and Appendix 1 of [6]). Besides pair-based models, this review did not identify another approach which can extend classic compartmental models beyond “instantaneous partnerships”. However, several hybrid models have been developed for HIV [41,42] wherein long-term pairs are explicitly modelled, but additional partnerships are modelled as instantaneous. When long-term partnership concurrency is low, such hybrid approaches may offer substantial improvements over fully instantaneous partnerships [7–9]. However, the high numbers of repeat clients reported by Swati FSW reflects high levels of concurrency which are difficult to model using a pair-based or hybrid approach.^9^ Thus, EPA represents an alternative to hybrid / pair-based models for such contexts, and a new solution to a longstanding modelling challenge [20].

EPA can also quantify the proportion of transmission-driven seroconcordance within sexual partnerships, which naturally accumulates during epidemic growth, and later declines alongside incidence. This phenomenon, captured by EPA but not classic approaches, decouples incidence from prevalence. Eames and Keeling [8] describe this accumulation as “*correlation of infection statuses of neighboring individuals*”. There are two main implications of this seroconcordance perspective. First, efforts to quantify serosorting — preferential selection of sexual partners with matching perceived HIV serostatus [44] — should likely focus on new partnerships or longitudinal data [28], since it may not be possible to distinguish intentional seroconcordance from transmission-driven seroconcordance in cross-sectional data [45]. Second, an alternate adjustment for inert sex acts in compartmental HIV models could make use of empirical data on seroconcordant partnerships. However, such an adjustment should carefully consider potential sources of biases and time trends.

Prior comparisons of classic compartmental models with pair-based models [7–9] and a stochastic dynamic network model [6] have shown that classic compartmental models can overestimate the initial epidemic growth rate and equilibrium prevalence. Such findings seem intuitive due to the immediate risk of onward transmission after acquisition under instantaneous partnerships. However, we showed how epidemic dynamics under instantaneous partnerships strongly depend on the partnership durations and change rates used. That is, when partnership durations were effectively capped at 1 year, the adjustment for inert sex acts has little effect, and modelled incidence was indeed overestimated relative to EPA. By contrast, when full partnership durations were used, modelled incidence was surprisingly similar to EPA. No adjustments for inert sex acts were described in [8,9], and the adjustments in [6] did not consider full partnership durations,^10^ making them closer to the partnership-year approaches.

In fact, many existing HIV transmission models are parameterized to adjust for inert sex acts per partnership-year, rather than total partnership duration [5]. This parameterization approach likely stems from sexual behaviour surveys commonly asking about numbers of any (new or ongoing *vs* only new) sexual partners within the past 12 months [46,47]; thus, total partnership durations are not actually considered. Since this approach effectively underestimates the number of inert sex acts in longer partnerships, it then overestimates transmission via longer partnerships. While lower risk groups often have more longer partnerships, higher risk is not necessarily synonymous with shorter partnerships, so the implications for risk groups are not straightforward. Our results also suggest that this bias might be addressed through model calibration, at least insofar as calibration data can inform the relative contribution of specific transmission pathways (combinations of risk groups and partnership types). Still, it may be better to avoid this risk of bias altogether by adjusting model inputs to account for total partnership duration — *i*.*e*., reducing partnership change rates to 1 / partnership duration, and increasing sex acts per partnership to coital frequency × partnership duration— as in the Rate-Duration approach in § 4.3.

Similarly, we would argue that force of infection equations should define a total incidence *rate* by summing risks across multiple partnerships per Eq. (9) when the computational timestep remains small, or else define an incidence *proportion* via the probability of escaping infection per Eq. (10) over larger timesteps (*e*.*g*., 1 year).

We also explored how “average partnerships” could reflect within-partnership heterogeneity and/or between-partnership heterogeneity in the probability of transmission per sex act. The correct choice is not always obvious, even for empirical data. For example, survey questions like “*Did you use a condom the last time you had sex?*” cannot distinguish between 50% condom use in 100% of partnerships *vs* 100% condom use in 50% of partnerships. While we showed that these two cases are not equal, we only found notable differences (*e*.*g*., > 10%) when cumulative risk is large — *e*.*g*., a high volume of sex and/or risk-increasing transmission modifiers. Thus, the distinction between within- *vs* between-partnership heterogeneity may be of little consequence. On the other hand, two challenges remain for calculating average probabilities of transmission per partnership. First, relative risks associated with transmission modifiers are typically quantified at the per act (*vs* per partnership) level, using exposure-stratified individual-level data [16,18,48]. Yet, these relative risks have been directly applied to average probabilities of transmission per partnership in several models. Such an approach would then underestimate the impact of risk-reducing modifiers (*e*.*g*., condoms) and overestimate the impact of risk-increasing modifiers (*e*.*g*., genital ulcer disease).^11^ Second, it remains unclear how *dynamic* transmission modifiers (*e*.*g*., condom use, infection stage, treatment uptake) should be modelled when aggregating sex acts across longer partnerships.

To conclude, we have identified four key areas of future work. First, considering the known limitations of EPA outlined in § 3.4, EPA should be compared and validated against a “gold standard” individual-based and/or pair-based model, similar to the experiments in [6]. Second, it would be helpful to explore in more detail which specific model parameters can compensate for differences between force of infection approaches during model calibration to common targets. Third, we developed EPA as part of the Eswatini HIV transmission model in [29], which includes 8 risk groups and 4 partnership types. A simpler “toy” model — *e*.*g*., with 2 risk groups and 2 partnerships types — may allow more precise characterization and validation of model dynamics under different conditions, and could be used as a reference implementation. To this end, we have developed such a model with code available online.^12^ Finally, while we have focused on HIV here, approximation of sexual partnership dynamics is also relevant for modelling other sexually transmitted infections [3]. Indeed, approximation of repeated contact dynamics in general is likely relevant for modelling a broad range of infectious diseases [49]. However, careful consideration should be given to infections with recovery and/or re-infection, as we have not yet considered how such processes should be modelled within the EPA framework.

## Data Availability

All relevant code and selected results are available at the GitHub link below.
No generative AI was used in any part of this work.

https://github.com/mishra-lab/hiv-model-eswatini

## Acknowledgements

We thank: Kristy Yiu, Samantha Lo (St. Michael’s Hospital Research Institute) for research coordination support; Linwei Wang, Huiting Ma, Alex Whitlock, Korryn Bodner (St. Michael’s Hospital Research Institute), Bheki Sithole, Laura Muzart (FHI 360 Eswatini), Lungile Khumalo (Voice of Our Voices Eswatini), Sindy Matse, Zandile Mnisi (Eswatini Ministry of Health), Michael Escobar, Rupert Kaul (University of Toronto), Stefan Baral, Sheree Schwartz, Amrita Rao, Carly Comins (Johns Hopkins University), Jeremy Goldhaber-Fiebert (Stanford University), and Leigh Johnson (University of Cape Town) for helpful discussions and support of model development.

## Notation reference

| Acronym | Definition |
|---|---|
| WPH | within-partnership heterogeneity |
| BPH | between-partnership heterogeneity |
| EPA | effective partnerships adjustment |
| CRD | classic rate-duration |
| CRY | classic rate-1-year |
| CPY | classic proportion-1-year |
| TDSC | transmission-driven seroconcordance |
| TPAF | transmission population-attributable fraction |
| FSW | female sex worker(s) |
| Symbol | Definition |
| *β* | probability of transmission per act |
| *B* | probability of transmission per partnership |
| *A* | number of sex acts per partnership |
| *F* | frequency of sex per partnership |
| *δ* | partnership duration |
| *K* | number of current partners per person |
| *Q* | rate of partnership change per person |
| *M* | population-level number of current partners |
| *S* | susceptible population size |
| *I* | infectious population size |
| *N* | total population size |
| *λ* | incidence rate per susceptible |
| *λ′* | transmission rate per infectious |
| Λ | population-level transmission rate |
| Index | Definition |
| *i* | self risk group |
| *i′* | partner’s risk group |
| *h′* | partner’s health status |
| *p* | partnership type |
| *p̄* | effective partners state |

## Footnotes

1 Eq. (1) assumes frequency-dependent rather than density-dependent transmission, which is almost always more appropriate for HIV [1].

2 Eq. (2) further assumes that contact rate and mixing by infection state is random.

3 Eq. (4) can also be reasonably approximated via the Poisson distribution *B* = 1 – *e*^−*βA*^ for small *β*.

4 In most compartmental models without repeated contacts (partnerships), this distinction is not possible or necessary, because all contacts (sex acts) between two compartments (risk groups) are assumed to be independent.

5 Individual-level factors should be aggregated as BPH because a given partner has exactly one current infection stage or treatment status; of course, this stage/status could evolve over the course the partnership, but this future trajectory is not explicitly modelled.

6 Popular numerical solvers (*e*.*g*., scipy.integrate.odeint in Python, [deSolve::lsoda](https://cran.r-project.org/web/packages/deSolve/index.html) in R, ode45 in MATLAB) often use adaptive timesteps for precision, but only pass the current time *t*, not the timestep size Δ_*t*_, to the derivative computing function.

7 If the timestep must remain large due to computational constraints, then modellers should consider whether any other rates, especially large rates, should be similarly adjusted for the timestep.

8 A preliminary version of this approach was presented in [25].

9 Indeed, the importance of partnership concurrency in HIV transmission has been discussed extensively [43].

10 The adjustments in [6] considered 1 month for main/spousal, 6 months for casual, and nothing for sex work partnerships; thus, repeat sex work contacts were not considered.

11 Modifying the transmission probability via relative risk *R* — per-act: *B*_*a*_ = (1 – (1 – *Rβ* )^*A*^) *vs* per-partnership: *B*_*p*_ = *R* (1 – (1 – *β* )^*A*^); thus: *B*_*a*_ > *B*_*p*_ if *R* < 1, and *B*_*a*_ < *B*_*p*_ if *R* > 1.

12 github.com/mishra-lab/epa-model-toy

